# Why is dengue unevenly distributed across Brazil? Socio-ecological determinants of municipality-level transmission patterns

**DOI:** 10.64898/2026.11.30.26369295

**Authors:** Iasmim Ferreira de Almeida, Raquel Martins Lana, Eduardo Correa Araujo, Flávio Codeço Coelho, Rachel Lowe, Claudia Torres Codeço

## Abstract

Dengue transmission in Brazil is highly heterogeneous across space and time, shaped by complex interactions among environmental, social, demographic, and epidemiological factors. We aimed to classify dengue transmission patterns across Brazil, characterize changes in these patterns between 2010–2016 and 2017–2022, and identify ecological and social factors related to the odds of continuous transmission in both periods. We analyzed dengue notification data for all 5,570 Brazilian municipalities together with ecological, climatic, demographic, and social indicators. Epidemiological descriptors capturing peak magnitude and timing, duration of periods with and without reported cases, seasonality, and mean incidence were extracted from dengue notification time series at municipal level. K-means clustering was applied independently to each study period to identify municipalities with similar transmission dynamics and binomial logistic regression models were used to examine factors related to the odds of continuous transmission. Five transmission patterns were identified among Brazilian municipalities: no-detected transmission (2010-2016 period: 5.1%; 2017-2022 period: 2.7%), episodic (30.9%, 3.1%), episodic/epidemic (52.2%, 50.6%), epidemic (11.5%, 13%), and persistent transmission (0.2%, 0.6%). The estimated effects of climatic and ecological factors on the odds of continuous transmission varied between periods, while previous transmission history emerged as a major predictor of continuous transmission in 2017–2022 . Similar transmission patterns were identified in both periods, with 69.9% of municipalities remaining in the same category, 17.5% shifting toward higher-persistence transmission patterns, and 12.6% shifting toward lower-persistence patterns. These findings show that dengue dynamics in Brazil involves both geographic spread and changes in transmission patterns within municipalities. Monitoring transmission trajectories through this classification protocol alongside demographic, ecological, and epidemiological characteristics may contribute to identify areas undergoing transmission intensification and support more territorially targeted surveillance and control strategies.

**Author Summary:** Dengue does not affect all parts of Brazil in the same way. Some municipalities experience only occasional cases, while others face recurrent epidemics or sustained transmission over time. We classified all 5,570 Brazilian municipalities according to their dengue transmission patterns during two periods, 2010–2016 and 2017–2022, and investigated the characteristics associated with more continuous transmission. We identified five patterns: no-detected transmission, episodic, episodic/epidemic, epidemic, and persistent transmission. Most municipalities remained in the same category over time, but many shifted toward more intense and sustained transmission, while the number of municipalities with no-detected transmission declined. Larger population size was strongly associated with continuous transmission, and municipalities with a previous history of continuous transmission were more likely to be classified as having continuous transmission in the subsequent period. These findings show that dengue expansion in Brazil involves not only more cases or new affected areas, but also changes in how consistently the disease circulates over time. Monitoring these local trajectories may help surveillance programs identify municipalities at greater risk of transmission intensification and better target dengue prevention and control strategies.

## Introduction

Worldwide, dengue is expanding into new territories while reaching unprecedented levels in endemic areas, posing an increasing threat to global health^1^. Brazil reflects both dimensions of this trend: transmission has expanded into previously less affected areas, including southern Brazil, while historically endemic regions have experienced increasingly intense outbreaks^2,3,4,5^.

Dengue virus comprises four serotypes and is transmitted primarily by *Aedes aegypti* mosquitoes^1,6^. The circulation of all four serotypes in Brazil since 2010, followed by the introduction of the *Aedes*-borne chikungunya and Zika viruses in 2014 and 2015, respectively, increased the complexity of arbovirus diagnosis, notification, surveillance, and control^7^. These challenges were further intensified during the COVID-19 pandemic, which disrupted health services and vector-control activities and affected arbovirus reporting^8^.

Dengue transmission results from interactions among climatic, environmental, demographic, and epidemiological factors. Temperature and moisture influence vector survival and transmission suitability, while inadequate sanitation, waste management, and water supply can create favorable breeding conditions. Population size, connectivity, population immunity, and the circulation of multiple serotypes further shape local transmission dynamics^9,10,11^. Across Brazil’s vast and heterogeneous territory, these factors combine differently, producing substantial spatial and temporal variation in dengue transmission.

Almeida et al. (2022)^12^ identified four dengue transmission patterns across six Brazilian states, demonstrating the value of time-series descriptors for characterizing local transmission dynamics. However, it remains uncertain whether comparable patterns can be identified consistently across all Brazilian municipalities, how municipalities transition between patterns over time, and which ecological and social factors are associated with sustained transmission.

We therefore extended this classification framework to all 5,570 Brazilian municipalities, compared transmission patterns between 2010–2016 and 2017–2022, and investigated the factors associated with continuous transmission in each period. By providing a reproducible national framework for identifying and monitoring heterogeneous dengue dynamics, this study offers evidence to support surveillance prioritization and regionally tailored control strategies.

## Methods

### Study area and design

Brazil covers approximately 8.5 million km² and is divided into five geographic regions: North, Northeast, Central-West, Southeast, and South. The country comprises 27 Federative Units and 5,570 municipalities (Fig. S1), with approximately 203 million inhabitants distributed across highly heterogeneous social and ecological contexts^13^.

This study was conducted at the municipal level and included all 5,570 Brazilian municipalities. Dengue transmission patterns were analyzed separately for two periods, 2010– 2016 and 2017–2022. The year 2017 was selected as the cutoff to distinguish the period encompassing the introduction and early co-circulation of chikungunya and Zika viruses in Brazil from the subsequent period, when arbovirus surveillance and diagnostic practices had become more established in the context of simultaneous circulation of these viruses. This temporal division also enabled assessment of the stability and change of dengue transmission patterns across two comparable multi-year periods.

### Data

We used reported dengue case data for all Brazilian municipalities for the 2010–2022 epidemiological years. Because each epidemiological year was defined as the period from epidemiological week 40 of one calendar year to week 39 of the following year, the complete study interval extended from September 2010 to September 2023. All reported dengue cases were included regardless of subsequent laboratory confirmation, given limitations in laboratory testing and variation in confirmation practices across states and years. Dengue data originated from the Brazilian Notifiable Diseases Information System (SINAN)^14^ and were obtained through the InfoDengue platform (https://info.dengue.mat.br/)^15^, an arbovirus surveillance system that aggregates and provides weekly municipality-level time series.

Municipal-level ecological, demographic, and infrastructure variables (S1 Table) were obtained from the Brazilian Institute of Geography and Statistics (IBGE)^13^. These included geographic region, population in 2010 and 2022, access to sanitation and waste collection, and altitude^13^. We also included the predominant biome of each municipality, classified as Amazon, Caatinga, Cerrado, Atlantic Forest, Pampa, or Pantanal^16^, and the Köppen climate classification, including Af, Am, Aw, As, BSh, Cfa, Cfb, Cwa, and Cwb climate types^17^ (Fig. S2).

Municipalities were classified as metropolitan (7.95%) or non-metropolitan 92.05%) according to Almeida et al. (2026)^18^, based on the hierarchy defined by the IBGE Regions of Influence of Cities (REGIC)^19^. Climate variables included seasonal-specific means (summer, autumn, winter, spring) of temperature, relative humidity, and precipitation for each municipality. These data were derived from the Copernicus ERA5-Land dataset^20^ and obtained through the Mosqlimate platform (https://mosqlimate.org)^21^, which integrates epidemiological, climatic, and mosquito-related data for arbovirus research and surveillance in Brazil. We additionally constructed variables representing the number of days per season meeting climatic conditions considered favorable to dengue transmission. These conditions were defined using thresholds previously associated with vector productivity and transmission suitability: temperature above 20 °C, precipitation above 10 mm, and relative humidity above 60%^22,23^. Seasonal stratification was used to capture intra-annual variation in climatic conditions across Brazil’s heterogeneous regions^24,25^ (S1 Table).

### Epidemiological descriptors

To characterize the dengue notification time series for each municipality, we calculated the 13 epidemiological descriptors proposed by Almeida et al. (2022)^12^, together with mean annual incidence (Inc). These descriptors summarize complementary dimensions of transmission dynamics, including epidemic peak characteristics, duration and frequency of periods with and without reported cases, transmission continuity, and seasonality.

Xp represents the maximum number of cases per epidemiological week, whereas Tp indicates the epidemiological week in which this maximum occurred. Dc3 and Dc6 represent the frequency of periods with at least three (Dc3) or six (Dc6) consecutive case-positive weeks (≥ 5 reported cases per week), respectively; Dcmax and Dcmed describe the maximum and median duration (in weeks) of these case-positive periods; and Dci represents the number of isolated weeks with reported cases, defined as single weeks with cases flanked by weeks without cases. Ds3, Ds6, Dsmax, and Dsmed provide the corresponding measures for consecutive periods with no reported cases (zero cases per week); P+ represents the proportion of epidemiological weeks with at least five reported cases. The trend-to-seasonality ratio (ST) expresses the ratio of long-term trend to the seasonal component of the time series, such that lower values indicate a stronger seasonal signal. Mean annual incidence (Inc) was calculated as the average of annual incidence over each study period, using the projected 2017 municipal population as the denominator. Further explanations regarding these metrics can be obtained in Almeida et al (2022)^12^.

All 14 epidemiological descriptors were calculated separately for each municipality and study period in R version 4.4.3^26^.

### Cluster analysis

K-means cluster analysis was conducted to group municipalities according to their dengue transmission patterns using 9 of the 14 epidemiological descriptors described above. Dsmed, Dcmed, P+, Dc6, and Ds6 were excluded because they showed high pairwise correlations (r ≥ 0.80) with other epidemiological descriptors retained in the analysis (Fig. S3).

For each municipality, annual values of each retained epidemiological descriptor were first calculated and then averaged within each study period, resulting in a single summary value per descriptor for each municipality in 2010–2016 and 2017–2022. These period-specific summary values were subsequently z-score standardized (mean zero and unit variance) across all municipality–period observations to ensure comparability among descriptors measured on different scales.

Municipalities with no reported dengue cases during a given study period, defined as Inc = 0, were excluded from the clustering procedure and classified a priori as having no detected transmission. K-means clustering^27^ was then applied separately to the remaining municipalities in each study period (n = 5,284 for 2010–2016 and n = 5,420 for 2017–2022). The optimal number of clusters was evaluated using the elbow method, based on the reduction in within-cluster variation as the number of clusters increased. Cluster separation was additionally assessed using the silhouette coefficient^28^.

To characterize and interpret the resulting clusters, the epidemiological descriptors were examined on their original, unstandardized scale, and their distributions were summarized for each cluster. The spatial distribution of cluster membership was also examined using maps for each study period. The four clusters obtained from k-means were interpreted and labeled according to their epidemiological profiles and, together with the a priori no detected transmission category, resulted in a five-category typology: no detected transmission, episodic, episodic/epidemic, epidemic, and persistent transmission, ordered by increasing transmission persistence. This framework extends the four transmission patterns proposed by Almeida et al. (2022)^12^ by explicitly including municipalities with no reported dengue cases as a separate category.

As a sensitivity analysis, an alternative clustering approach, Partitioning Around Medoids (PAM), was also evaluated, and the resulting cluster assignments were compared with those obtained using k-means^27^. Detailed results of descriptor correlations, cluster selection, cluster characteristics, sensitivity analyses, and validation are provided in S1 File.

### Cross-period comparison of municipal transmission classifications

For each municipality, classifications from the two periods were compared. Municipalities remaining in the same category were considered stable, whereas transitions to a category with higher or lower persistence were classified as shifts toward more or less persistent transmission, respectively. Transitions were summarized for Brazil as a whole and separately by geographic region (S2 Table).

### Modeling

To investigate ecological and social factors related to the odds of dengue transmission, the five transmission patterns were collapsed into a binary outcome. Municipalities classified as epidemic or persistent were coded as 1, representing higher-persistence transmission patterns (hereafter referred to as continuous transmission), whereas those classified as having no detected transmission, episodic, or episodic/epidemic were coded as 0 (sporadic transmission). This threshold separated municipalities with lower-persistence patterns from those with epidemic or persistent transmission, and was chosen to balance interpretability and inference stability.

Categorical variables were summarized using absolute and relative frequencies, and continuous variables using means and standard deviations. Candidate predictors were initially evaluated in univariable logistic regression models, from which unadjusted odds ratios and 95% confidence intervals were estimated. Variables with p ≤ 0.20 were considered for inclusion in the multivariable models. Pairwise correlations among candidate predictors were subsequently examined, and when the absolute correlation coefficient between two variables exceeded 0.80, one was excluded based on conceptual relevance, data completeness, and model parsimony.

Separate multivariable logistic regression models^29^ were fitted for the 2010–2016 and 2017–2022 periods. The 2010–2016 model included the environmental and social candidate predictors described above. An independent model was then fitted for 2017–2022 with the same set of predictors, additionally including the municipality’s binary transmission classification in 2010–2016 (continuous vs. sporadic) to account for previous transmission status and assess persistence in municipal transmission classification across periods. Reference categories for the categorical predictors were non-metropolitan municipalities (municipal status), the Southeast region (region), the Atlantic Forest biome (biome), and the Aw climate type (climate).

After fitting the initial multivariable models, final models were selected using a stepwise procedure based on the Akaike Information Criterion (AIC)^30^. Multicollinearity in the selected models was assessed using the variance inflation factor (VIF)^31^, with values greater than 10 considered indicative of potentially problematic collinearity, and influential observations were evaluated using standardized residuals and leverage measures. Model estimates were reported as adjusted odds ratios (ORs) with 95% confidence intervals, and statistical significance was defined as p ≤ 0.05.

Model performance was assessed using Nagelkerke^32^ and McFadden^33^ pseudo-R², the area under the receiver operating characteristic curve (AUC)^34^, and overall classification accuracy. Detailed information on variable selection, exclusion criteria, model diagnostics, and performance is provided in the supplementary files.

## Results

Brazil reported 10,295,849 dengue cases during 2010–2016 and 10,587,196 cases during 2017–2022, corresponding to an approximate attack rate of 5% in each period. Both periods were characterized by marked seasonality and three major epidemic peaks each (Fig. 1). Epidemic peaks are higher in the second period, reaching the top value in 2023-2024.

**Fig. 1.**
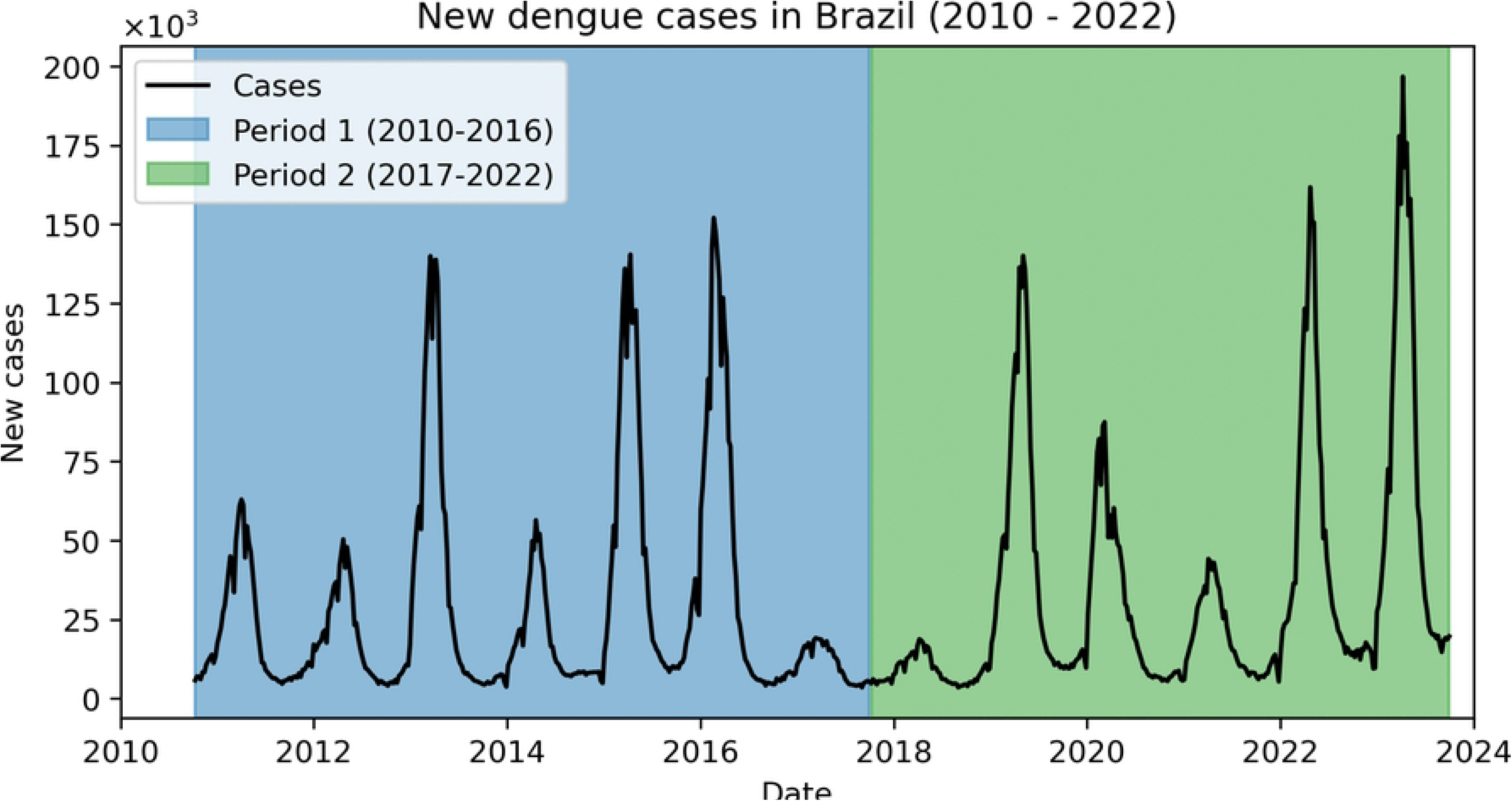
National time series of reported dengue cases in Brazil across the two study periods. The purple shaded area represents Period 1 (epidemiological years 2010–2016), extending from epidemiological week 40 of 2010 to week 39 of 2017. The green shaded area represents Period 2 (epidemiological years 2017–2022), extending from epidemiological week 40 of 2017 to week 39 of 2023. The black line shows weekly reported dengue cases in Brazil.

Climatic conditions were also broadly similar between the two study periods. Mean summer temperature remained at 24.7 °C, while mean spring temperature increased slightly from 24.1 °C in 2010–2016 to 24.4 °C in 2017–2022. Relative humidity was highest in summer (approximately 76.0–77.0%) and lowest in winter (65.5–66.7%). Precipitation was also highest in summer, ranging from 1,885.0 to 1,935.4 mm, and lowest in winter, decreasing from 670.0 mm in the first period to 549.5 mm in the second. Complete climate statistics by season are presented in Table 1.

**Table 1.** Distribution of dengue transmission patterns according to ecological and social factors of the municipalities.

| **Transmission Patterns** | **Brasil** |  | **Sporadic** |  | **Continuous** |  | ***p-value*** |  |
| **Eco-social Determinants/Period** | **2010-2016** | **2017-2022** | **2010-2016** | **2017-2022** | **2010-2016** | **2017-2022** | **2010-2016** | **2017-2022** |
| **Categorical Variables** | **(n (%))** | **(n (%))** | **(n (%))** | **(n (%))** | **(n (%))** | **(n (%))** |  |  |
|---|---|---|---|---|---|---|---|---|
| **Region Types** |  | - |  |  |  |  | < 0.0001 | < 0.0001 |
| Metropolitan | 445 (7.99%) | - | 281(5.7%) | 289(6%) | 164(25%) | 156(20.6%) |  |  |
| Non-metropolitan | 5125 (92.01%) | - | 4634(94.3%) | 4523(94%) | 491(75%) | 602(79.4%) |  |  |
| **Geographic Region** |  | - |  |  |  |  | < 0.0001 | < 0.0001 |
| 1 - North | 450 (8.08%) | - | 377(83.8%) | 401(89.1%) | 73(16.2%) | 49(10.9%) |  |  |
| 2 - Northeast | 1794 (32.21%) | - | 1626(90.6%) | 1677(93.5%) | 168(9.4%) | 117(6.5%) |  |  |
| 3 - Southeast | 1668 (29.95%) | - | 1395(83.6%) | 1315(78.8%) | 273(16.4%) | 353(21.2%) |  |  |
| 4 - South | 1191 (21.38%) | - | 1138(95.5%) | 1078(90.5%) | 53(4.5%) | 113(9.5%) |  |  |
| 5 - Central-West | 467 (8.38%) | - | 379(81.2%) | 341(73%) | 88(18.8%) | 126(27%) |  |  |
| **Biomes** |  | - |  |  |  |  | < 0.0001 | < 0.0001 |
| Amazon | 503 (9.03%) | - | 430(85.5%) | 447(88.9%) | 73(14.5%) | 56(11.1%) |  |  |
| Caatinga | 1095 (19.66%) | - | 986(90%) | 1024(93.5%) | 109(10%) | 71(6.5%) |  |  |
| Cerrado | 1062 (19.07%) | - | 922(86.8%) | 876(82.5%) | 140(13.2%) | 186(17.5%) |  |  |
| Atlantic Forest | 2741 (49.21%) | - | 2411(88%) | 2302(84%) | 330(12%) | 439(16%) |  |  |
| Pampa | 160 (2.87%) | - | 159(99.4%) | 159(99.4%) | 1(0.6%) | 1(0.6%) |  |  |
| Pantanal | 9 (0.16%) | - | 7(77.8%) | 4(44.4%) | 2(22.2%) | 5(55.6%) |  |  |
| **Climate Types (Köppen)** |  | - |  |  |  |  | < 0.0001 | < 0.0001 |
| Af | 220 (3.95%) | - | 176(80%) | 182(82.7%) | 44(20%) | 38(17.3%) |  |  |
| Am | 396 (7.11%) | - | 314(79.3%) | 325(82.1%) | 82(20.7%) | 71(17.9%) |  |  |
| As | 892 (16.01%) | - | 797(89.3%) | 829(92.9%) | 95(10.7%) | 63(7.1%) |  |  |
| Aw | 1337 (24%) | - | 1156(86.5%) | 1094(81.8%) | 181(13.5%) | 243(18.2%) |  |  |
| BSh | 420 (7.54%) | - | 380(90.5%) | 392(93.3%) | 40(9.5%) | 28(6.7%) |  |  |
| Cfa | 1138 (20.43%) | - | 1036(91%) | 964(84.7%) | 102(9%) | 174(15.3%) |  |  |
| Cfb | 405 (7.27%) | - | 381(94.1%) | 374(92.3%) | 24(5.9%) | 31(7.7%) |  |  |
| Cwa | 407 (7.31%) | - | 344(84.5%) | 326(80.1%) | 63(15.5%) | 81(19.9%) |  |  |
| Cwb | 355 (6.37%) | - | 331(93.2%) | 326(91.8%) | 24(6.8%) | 29(8.2%) |  |  |
| **Eco-social Determinants/Period** | **2010-2016** | **2017-2022** | **2010-2016** | **2017-2022** | **2010-2016** | **2017-2022** | **2010-2016** | **2017-2022** |
| **Numerical Variables** | **(mean(sd))** | **(mean(sd))** | **(mean(sd))** | **(mean(sd))** | **(mean(sd))** | **(mean(sd))** |  |  |
| **Population 2010** | 34277.77 (203094.37) | - | 15885.24 (24273.87) | - | 172151.57 (569633.99) | - |  |  |
| **Population 2022** | - | 37298.08 (218349.41) | - | 17153.71 (27077.65) | - | 165180.25 (571625.52) | < 0.0001 | < 0.0001 |
| **Proportion of waste collection** | 70.21 (21.92) | 70.21 (21.92) | 69.61 (22.22) | 69.03 (22.21) | 74.67 (18.88) | 77.68 (18.3) | < 0.0001 | < 0.0001 |
| **Proportion of sanitation coverage** | 42.25 (31.26) | 42.27 (31.27) | 41.66 (31.07) | 41.02 (30.77) | 46.63 (32.33) | 50.23 (33.24) | < 0.0001 | < 0.0001 |
| **Altitude** | 451.43 (286.17) | 451.24 (286.21) | 456.39 (287.47) | 449.7 (291.08) | 414.19 (273.4) | 460.96 (252.84) | 0.0003 | 0.314 |
| **Mean temperature** |  |  |  |  |  |  |  |  |
| Autumn | 22.25 (3.53) | 22.26 (3.3) | 22.15 (3.63) | 22.23 (3.43) | 22.97 (2.56) | 22.43 (2.28) | < 0.0001 | < 0.0001 |
| Spring | 24.06 (3.17) | 24.38 (3.13) | 23.99 (3.26) | 24.33 (3.24) | 24.6 (2.32) | 24.68 (2.22) | < 0.0001 | < 0.0001 |
| Summer | 24.67 (1.84) | 24.67 (1.87) | 24.62 (1.88) | 24.64 (1.92) | 25.0 (1.48) | 24.84 (1.53) | < 0.0001 | < 0.0001 |
| Winter | 21.5 (4.28) | 21.71 (4.28) | 21.38 (4.39) | 21.65 (4.45) | 22.44 (3.22) | 22.07 (2.94) | < 0.0001 | < 0.0001 |
| **Mean humidity** |  |  |  |  |  |  |  |  |
| Autumn | 76.6 (7.85) | 75.44 (7.83) | 76.56 (7.94) | 75.84 (7.7) | 76.91 (7.19) | 72.92 (8.13) | 0.005 | < 0.0001 |
| Spring | 70.76 (9.26) | 70.28 (9.34) | 70.62 (9.38) | 70.23 (9.5) | 71.84 (8.28) | 70.57 (8.27) | < 0.0001 | 0.024 |
| Summer | 76.77 (7.83) | 76.98 (6.94) | 76.63 (7.89) | 76.81 (7.1) | 77.8 (7.23) | 78.05 (5.63) | < 0.0001 | < 0.0001 |
| Winter | 66.7 (13.34) | 65.47 (13.68) | 66.9 (13.42) | 66.11 (13.67) | 65.17 (12.68) | 61.45 (13.09) | < 0.0001 | < 0.0001 |
| **Total precipitation** |  |  |  |  |  |  |  |  |
| Autumn | 1201.92 (808.55) | 1132.71 (887.01) | 1203.77 (809.45) | 1169.49 (902.03) | 1187.98 (801.6) | 899.01 (743.49) | 0.214 | < 0.0001 |
| Spring | 1444.12 (807.49) | 1365.06 (758.55) | 1438.04 (810.91) | 1341.43 (770.64) | 1489.8 (779.85) | 1515.21 (657.17) | < 0.0001 | < 0.0001 |
| Summer | 1885.0 (1037.27) | 1935.42 (989.91) | 1864.69 (1028.18) | 1912.53 (1010.49) | 2037.61 (1091.19) | 2080.86 (832.97) | < 0.0001 | < 0.0001 |
| Winter | 669.97 (754.41) | 549.53 (607.95) | 689.91 (774.38) | 568.89 (628.11) | 520.18 (560.6) | 426.48 (440.15) | < 0.0001 | < 0.0001 |
| **Mean number of days with temperature > 20°C** |  |  |  |  |  |  |  |  |
| Autumn | 66.91 (30.1) | 68.11 (28.77) | 65.85 (30.87) | 67.49 (29.78) | 74.86 (22.02) | 72 (20.88) | < 0.0001 | < 0.0001 |
| Spring | 77.57 (20.46) | 79.02 (19.7) | 76.72 (21.17) | 78.16 (20.46) | 84.02 (12.15) | 84.54 (12.65) | < 0.0001 | < 0.0001 |
| **Eco-social Determinants/Period** | **2010-2016** | **2017-2022** | **2010-2016** | **2017-2022** | **2010-2016** | **2017-2022** | **2010-2016** | **2017-2022** |
| Summer | 87.33 (7.87) | 87.07 (8.38) | 87.06 (8.26) | 86.75 (8.85) | 89.34 (3.16) | 89.09 (3.67) | < 0.0001 | < 0.0001 |
| Winter | 59.12 (34.88) | 60.61 (34.25) | 58.01 (35.53) | 59.91 (35.28) | 67.45 (28.1) | 65.05 (26.38) | < 0.0001 | < 0.0001 |
| **Mean number of days with humidity > 60%** |  |  |  |  |  |  |  |  |
| Autumn | 83.58 (16.26) | 82.03 (15.94) | 83.41 (16.58) | 82.82 (15.41) | 84.89 (13.6) | 77.05 (18.18) | < 0.0001 | < 0.0001 |
| Spring | 71.59 (23.69) | 70.84 (23.81) | 71.28 (24.1) | 70.84 (24.52) | 73.95 (20.14) | 70.88 (18.71) | < 0.0001 | 0.911 |
| Summer | 82.21 (15.64) | 83.45 (12.57) | 81.93 (15.93) | 83.11 (13.04) | 84.25 (13.06) | 85.62 (8.71) | < 0.0001 | < 0.0001 |
| Winter | 61.57 (33.04) | 58.81 (34.8) | 62.01 (33.16) | 60.38 (34.77) | 58.28 (31.94) | 48.88 (33.37) | < 0.0001 | < 0.0001 |
| **Mean number of days with total precipitation > 10 mm** |  |  |  |  |  |  |  |  |
| Autumn | 26.77 (15.64) | 25.04 (17.03) | 26.53 (15.45) | 25.69 (17.14) | 28.62 (16.93) | 20.92 (15.65) | < 0.0001 | < 0.0001 |
| Spring | 30.2 (16.73) | 29.12 (15.93) | 29.86 (16.62) | 28.48 (16.14) | 32.72 (17.36) | 33.23 (13.87) | < 0.0001 | < 0.0001 |
| Summer | 41.57 (20.41) | 42.19 (18.71) | 41.08 (20.34) | 41.65 (19.08) | 45.21 (20.6) | 45.62 (15.75) | < 0.0001 | < 0.0001 |
| Winter | 13.72 (14.48) | 12.1 (13.32) | 13.86 (14.48) | 12.43 (13.59) | 12.69 (14.42) | 10.0 (11.26) | < 0.0001 | < 0.0001 |
| **Mean number of days with humidity > 60% and temperature > 20°C** |  |  |  |  |  |  |  |  |
| Autumn | 58.8 (28.63) | 59.22 (28.11) | 57.56 (29.12) | 59.27 (28.88) | 68.11 (22.62) | 58.94 (22.67) | < 0.0001 | 0.459 |
| Spring | 59.04 (24.16) | 59.24 (24.4) | 57.88 (24.43) | 58.37 (25.11) | 67.73 (19.99) | 64.74 (18.37) | < 0.0001 | < 0.0001 |
| Summer | 79.26 (16.32) | 80.43 (14.06) | 78.72 (16.63) | 79.78 (14.59) | 83.31 (13.11) | 84.55 (9.02) | < 0.0001 | < 0.0001 |
| Winter | 31.11 (32.65) | 30.77 (33.21) | 30.37 (32.58) | 31.28 (33.75) | 36.66 (32.63) | 27.51 (29.37) | < 0.0001 | < 0.0001 |

These patterns at national level hide strong spatial heterogeneities at local level. In the next section, the municipality-level transmission patterns are analyzed.

### Dengue transmission patterns identified in 2010-2016

Based on the cluster analysis, Brazilian municipalities were classified into five dengue transmission patterns, characterized by increasing levels of transmission frequency, intensity, and persistence, as illustrated in Fig. 2. The persistent transmission pattern was characterized by sustained case occurrence, long consecutive periods with reported cases, and less pronounced seasonality. During 2010–2016, municipalities with persistent transmission were concentrated in the Southeast region (n = 8), including five in the state of São Paulo, two in Minas Gerais, and one in Rio de Janeiro. No municipalities with this pattern were observed in the South or North regions (S2 Table).

**Fig. 2.**
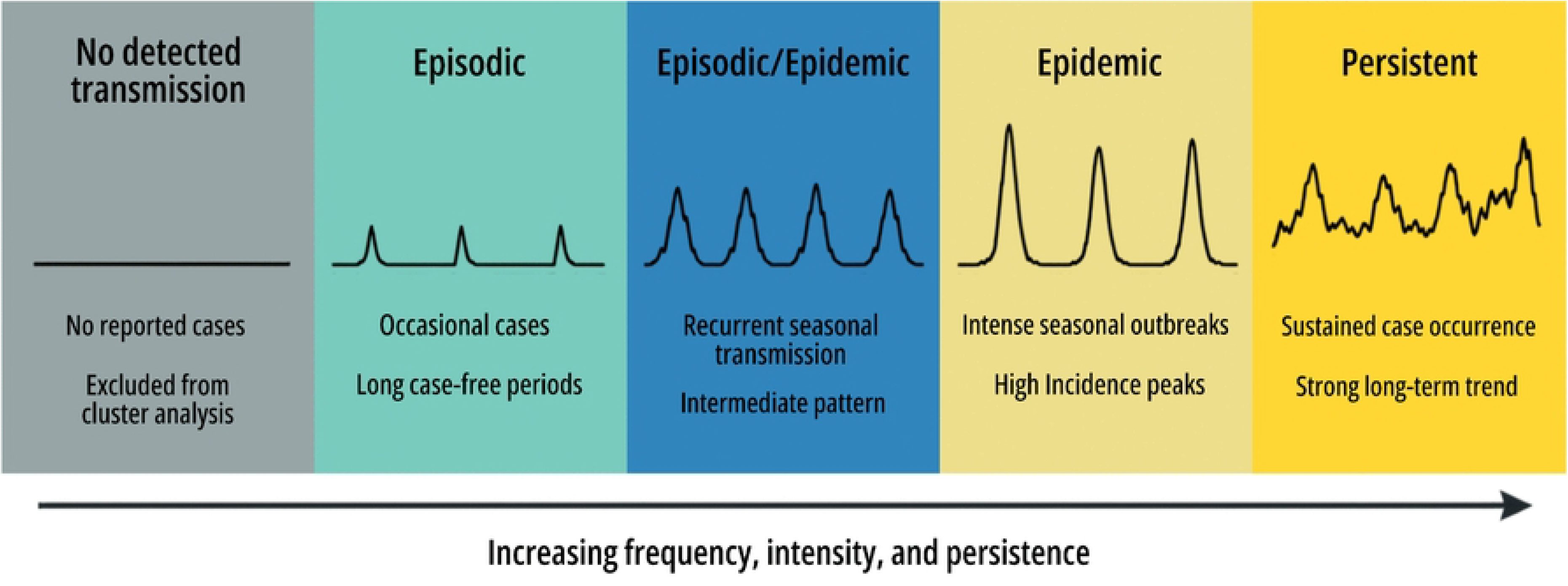
Conceptual representation of dengue transmission patterns identified across Brazilian municipalities.

The second class is the epidemic transmission pattern, characterized by strong seasonal outbreaks with high incidence peaks. This pattern was found during the 2010-2016 period, in 642 municipalities (11.5%), mostly concentrated in the Southeast region (n = 265; 15.9%), especially in São Paulo state (n = 138), followed by the Northeast region (n = 166; 9.25%) (S2 Table).

The episodic/epidemic pattern represented an intermediate state, with recurrent seasonal transmission and occasional epidemic activity. This pattern was predominant in all regions of the country, but the South. The highest concentration occurred in the Southeast region, especially in Minas Gerais, with 449 municipalities, and São Paulo with 439 municipalities; The northeast region had high representation of this pattern, especially in Bahia, with 287 municipalities.

The least persistent class, episodic Transmission pattern, was characterized by occasional case occurrence, low peaks, and long periods without reported cases. The South region had the largest number of municipalities with this pattern during the 2010-2016 period, totaling 598 municipalities, mostly in Rio Grande do Sul. Finally, municipalities with no detected transmission corresponded to 5.1% of all municipalities (n = 286), concentrated mainly in the South region, with 234 municipalities, particularly in Santa Catarina, and Rio Grande do Sul. There were 12 municipalities in the North and Southeast regions (S2 Table). Detailed information on cluster selection, epidemiological descriptors, and pattern interpretation is provided in supplementary files.

Municipalities with more sporadic transmission (category that includes municipalities with no-detected transmission, episodic and episodic/epidemic patterns) were predominantly non-metropolitan, with population below 20,000 inhabitants, located mainly in the Northeast and South regions, characterized by belonging to Atlantic Forest, Caatinga, and Cerrado biomes and Aw and Cfa climate types. In contrast, municipalities with more continuous dengue transmission (epidemic or persistent) were more frequently metropolitan municipalities with populations above 160,000 inhabitants, located in the Southeast, Central-West, and Northeast regions, characterized by Atlantic Forest and Cerrado biomes, and the same Aw and Cfa climates, generally experiencing higher temperatures and precipitation, especially during summer and spring.

### Epidemiological transitions

Most Brazilian municipalities maintained the same dengue transmission pattern between 2010–2016 and 2017–2022. Overall, 3,893 of 5,570 municipalities (69.9%) remained in the same category. Nevertheless, substantial changes were observed: 973 municipalities (17.5%) shifted toward higher-persistence transmission patterns, whereas 704 (12.6%) shifted toward lower-persistence patterns. Thus, although stability predominated, transitions toward more sustained transmission were more frequent than transitions in the opposite direction.

Persistent transmission expanded from 13 to 32 municipalities, while epidemic transmission increased from 642 to 726 (13% increase). The episodic/epidemic pattern remained the most frequent category in both periods, although it decreased 3%, from 2,907 to 2,821 municipalities. Episodic transmission increased 6.4%, from 1,722 to 1,841 municipalities, whereas the number of municipalities with no-detected transmission declined markedly, from 286 to 150 (−47%). Among those shifting toward higher persistence, 194 shifted from no detected transmission to episodic transmission, 478 from episodic to episodic/epidemic transmission, and 272 from episodic/epidemic to epidemic transmission. Together, these findings indicate that dengue expansion in Brazil involved not only the detection of transmission in previously unaffected municipalities, but also the progression of many municipalities toward more sustained transmission patterns (Fig. 3).

**Fig. 3.**
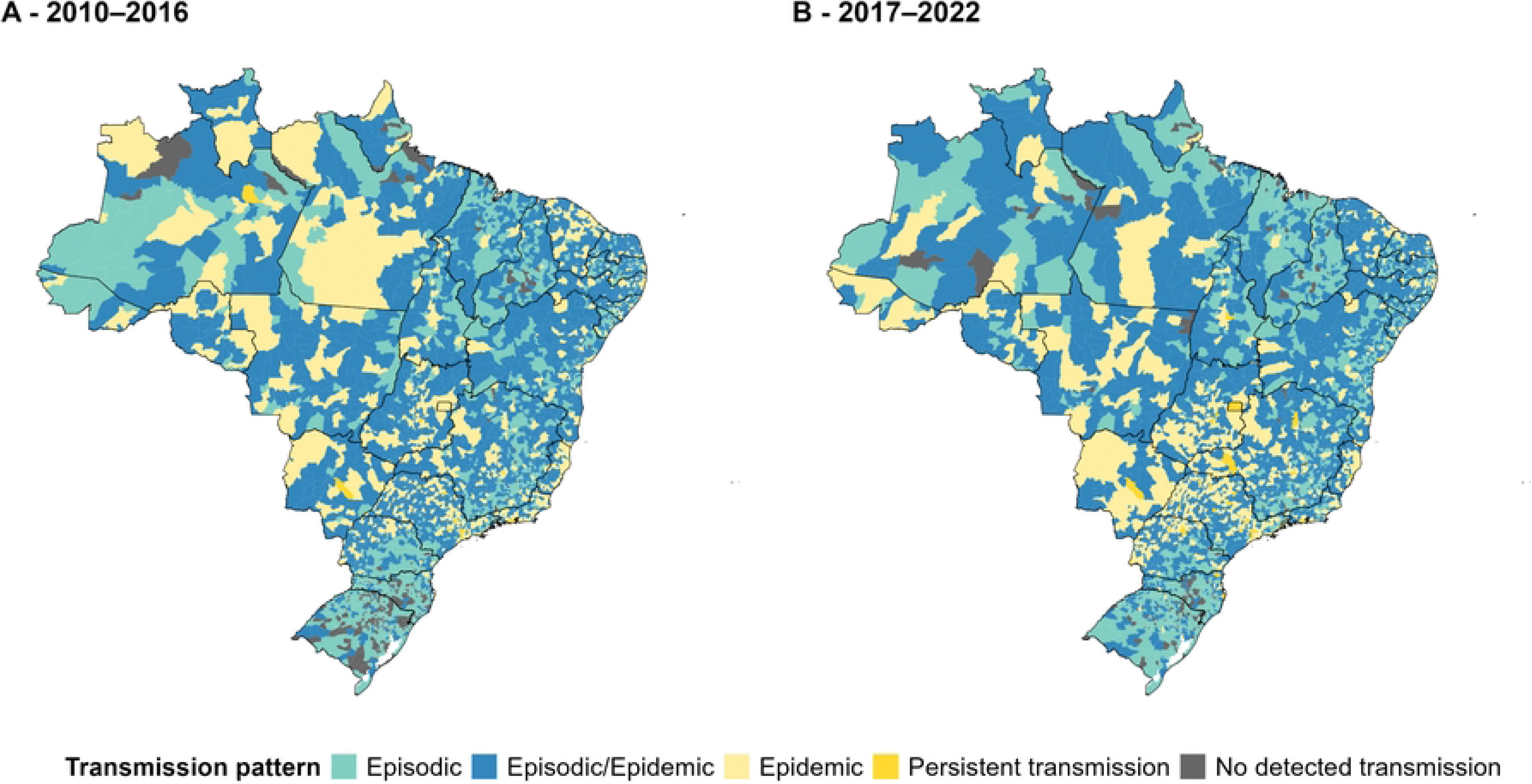
Spatial distribution of dengue transmission patterns across Brazilian municipalities in the two study periods. (A) 2010–2016. (B) 2017–2022.

Transition matrices by region (Fig. 4) revealed substantial heterogeneity in how these changes occurred across Brazil. In the North and Northeast, municipalities transitioned in both directions, indicating simultaneous processes of increasing and decreasing transmission persistence. In the Southeast, high transitions from lower persistence classes toward epidemic transmission and from no-detected transmission to different levels of transmission, were particularly evident in Minas Gerais. In the South, five new municipalities with persistent transmission emerged during 2017–2022, a pattern not identified in the region during 2010– 2016. The South also showed substantial movement from no-detected and episodic categories toward higher-persistence transmission. In the Central-West, three municipalities, including the Federal District, shifted from epidemic to persistent transmission, while 10.5% of municipalities transitioned from the episodic/epidemic to the epidemic pattern.

**Fig. 4.**
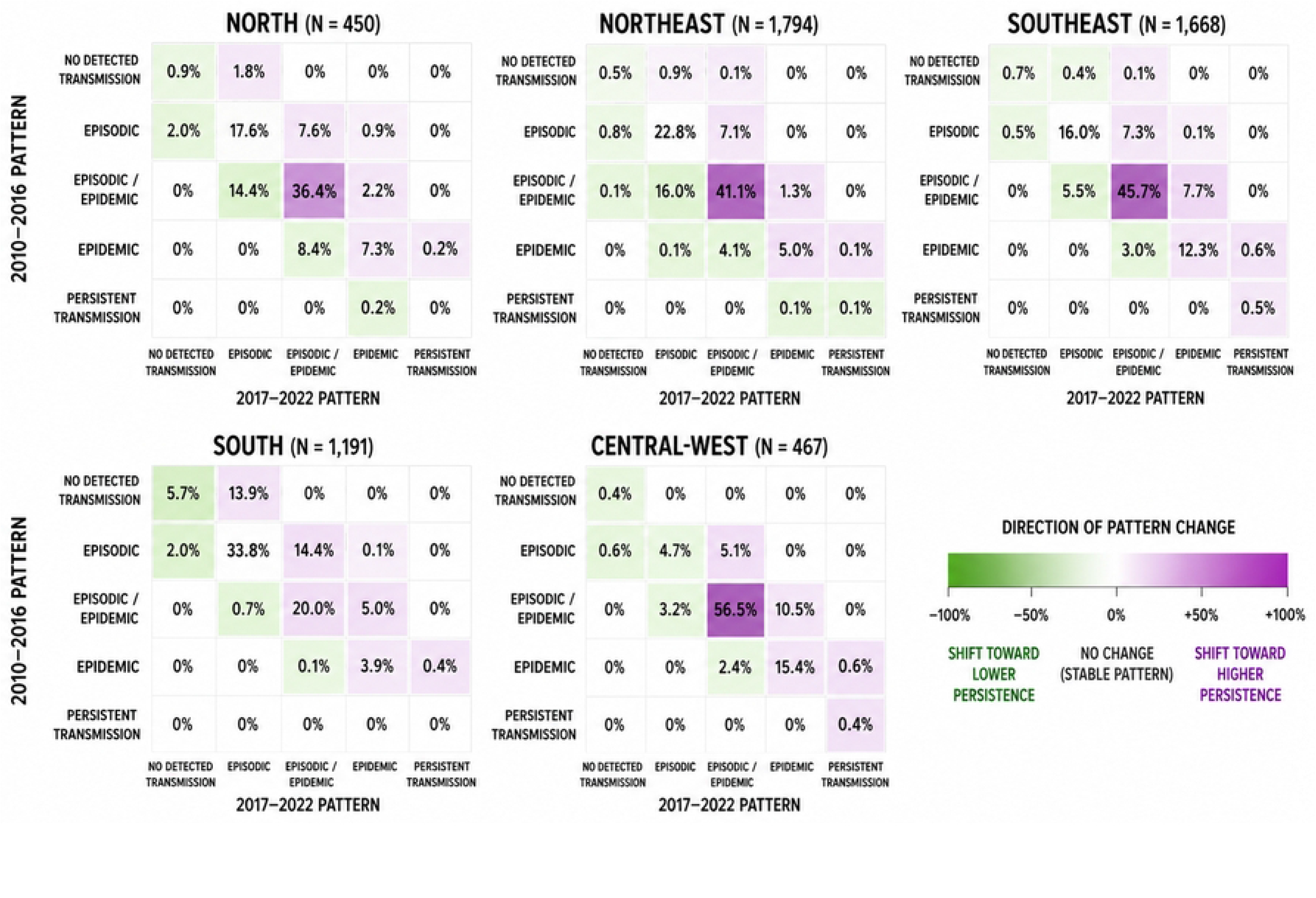
Changes in dengue transmission patterns between 2010–2016 and 2017–2022 across Brazilian geographic regions. Heatmaps show transitions in municipal dengue transmission patterns between 2010–2016 (rows) and 2017–2022 (columns) for each Brazilian geographic region. Transmission patterns are ordered from lower to higher persistence: no-detected transmission, episodic, episodic/epidemic, epidemic, and persistent transmission. Values represent the percentage of municipalities within each region corresponding to each transition. Green cells indicate transitions toward lower-persistence patterns, whereas purple cells indicate transitions toward higher-persistence patterns; greater colour intensity represents a higher percentage of municipalities. Cells on the diagonal represent municipalities that remained in the same transmission pattern between periods. White cells indicate transitions that were not observed. For more details, see S2 table.

### Factors related to continuous dengue transmission in the 2010– 2016 period

Logistic models were fitted to identify factors related to two patterns of dengue transmission in the 2010–2016 period: continuous transmission (including both persistent and epidemic classes) and no-detected transmission. The final model, with 14 covariates, showed adequate goodness-of-fit and accuracy (Table 2; Fig. S4). Complete information on variable selection, model diagnostics, and goodness-of-fit is provided in the supplementary files.

**Table 2.** Ecological and social factors related to the odds of continuous dengue transmission in Brazilian municipalities, 2010–2016.

| ***2010-2016*** |  |  |  |  |
| **Eco-social determinants** | **OR** | **Lower 95% CI** | **Upper 95% CI** | ***p-value*** |
|---|---|---|---|---|
| **Geographic Region** |  |  |  |  |
| North | 0.63 | 0.24 | 1.61 | 0.331 |
| Northeast | 0.02 | 0.01 | 0.05 | < 0.0001 |
| South | 2.40 | 1.16 | 4.98 | 0.018 |
| Central-West | 0.89 | 0.45 | 1.72 | 0.724 |
| **Population 2010 (Log10)** | 683.95 | 423.43 | 1,138.38 | < 0.0001 |
| **Biomes** |  |  |  |  |
| Amazon | 0.03 | 0.01 | 0.07 | < 0.0001 |
| Caatinga | 1.95 | 0.97 | 4.01 | 0.064 |
| Cerrado | 0.25 | 0.15 | 0.43 | < 0.0001 |
| Pampa | 0.05 | 0.00 | 0.98 | 0.106 |
| Pantanal | 0.02 | 0.00 | 0.15 | < 0.0001 |
| **Climate Types (Köppen)** |  |  |  |  |
| Af | 1.23 | 0.60 | 2.50 | 0.571 |
| Am | 1.61 | 0.87 | 2.97 | 0.130 |
| As | 1.31 | 0.62 | 2.78 | 0.480 |
| BSh | 2.52 | 0.94 | 6.81 | 0.067 |
| Cfa | 2.85 | 1.26 | 6.41 | 0.012 |
| Cfb | 0.64 | 0.18 | 2.30 | 0.497 |
| Cwa | 0.80 | 0.36 | 1.73 | 0.566 |
| Cwb | 0.85 | 0.23 | 3.13 | 0.813 |
| **Altitude** | 1.00 | 1.00 | 1.01 | < 0.0001 |
| **Mean temperature in autumn** | 2.47 | 1.87 | 3.29 | < 0.0001 |
| **Mean humidity in summer** | 1.12 | 1.05 | 1.19 | < 0.0001 |
| **Total precipitation in spring** | 1.00 | 1.00 | 1.00 | < 0.0001 |
| **Total precipitation in summer** | 0.99 | 0.99 | 1.00 | 0.001 |
| **Mean number of days with temperature > 20°C in spring** | 2.28 | 1.56 | 3.37 | < 0.0001 |
| **Mean number of days with humidity > 60% in autumn** | 1.12 | 1.08 | 1.17 | < 0.0001 |
| **Mean number of days with humidity > 60% in spring** | 1.86 | 1.32 | 2.66 | < 0.0001 |
| **Mean number of days with humidity > 60% and temperature > 20°C in autumn** | 0.94 | 0.90 | 0.97 | 0.001 |
| **Mean number of days with humidity > 60% and temperature > 20°C in spring** | 0.53 | 0.37 | 0.75 | < 0.0001 |

According to the fitted model (Table 2), the adjusted odds of continuous transmission in the 2010–2016 period were similar across the Southeast, North, and Central-West regions. Meanwhile, the South region presented higher odds than the Southeast (OR = 2.40, 95% CI = 1.16–4.98), whereas the Northeast presented the lowest odds (OR = 0.02, 95% CI = 0.01–0.05). Biome was also a strong predictor, with municipalities in the Atlantic Forest presenting the highest odds. Climate types did not discriminate strongly between transmission patterns; only Cfa presented significantly higher adjusted odds of continuous transmission compared with the reference category Aw (OR = 2.85, 95% CI = 1.26–6.41). Population size was also a strong predictor. Nine covariates in the final model described seasonal climate characteristics. Among the seasonal averages, the following remained in the model: mean autumn temperature, mean summer relative humidity, and total precipitation in spring and summer. Each 1°C increase in mean autumn temperature corresponded to higher adjusted odds of continuous transmission (OR = 2.47, 95% CI = 1.87–3.29); each one-percentage-point increase in mean summer relative humidity corresponded to a 12% increase in the odds (OR = 1.12, 95% CI = 1.05–1.19). The number of suitable days was also an important predictor of continuous transmission in both spring and autumn. However, the number of days simultaneously exceeding 20°C and 60% relative humidity showed an inverse pattern, with lower odds of continuous transmission as the number of such days increased in spring and autumn.

### Factors related to continuous dengue transmission in the 2017– 2022 period

To identify factors related to the maintenance of or transition to continuous dengue transmission in the second study period, 2017–2022, the 2010–2016 transmission status was included in the model as a covariate, together with the eco-social variables (Table 3; Fig. S5). The final model included nine covariates; all of them, except precipitation in winter, were also present in the 2010–2016 model.

**Table 3.**
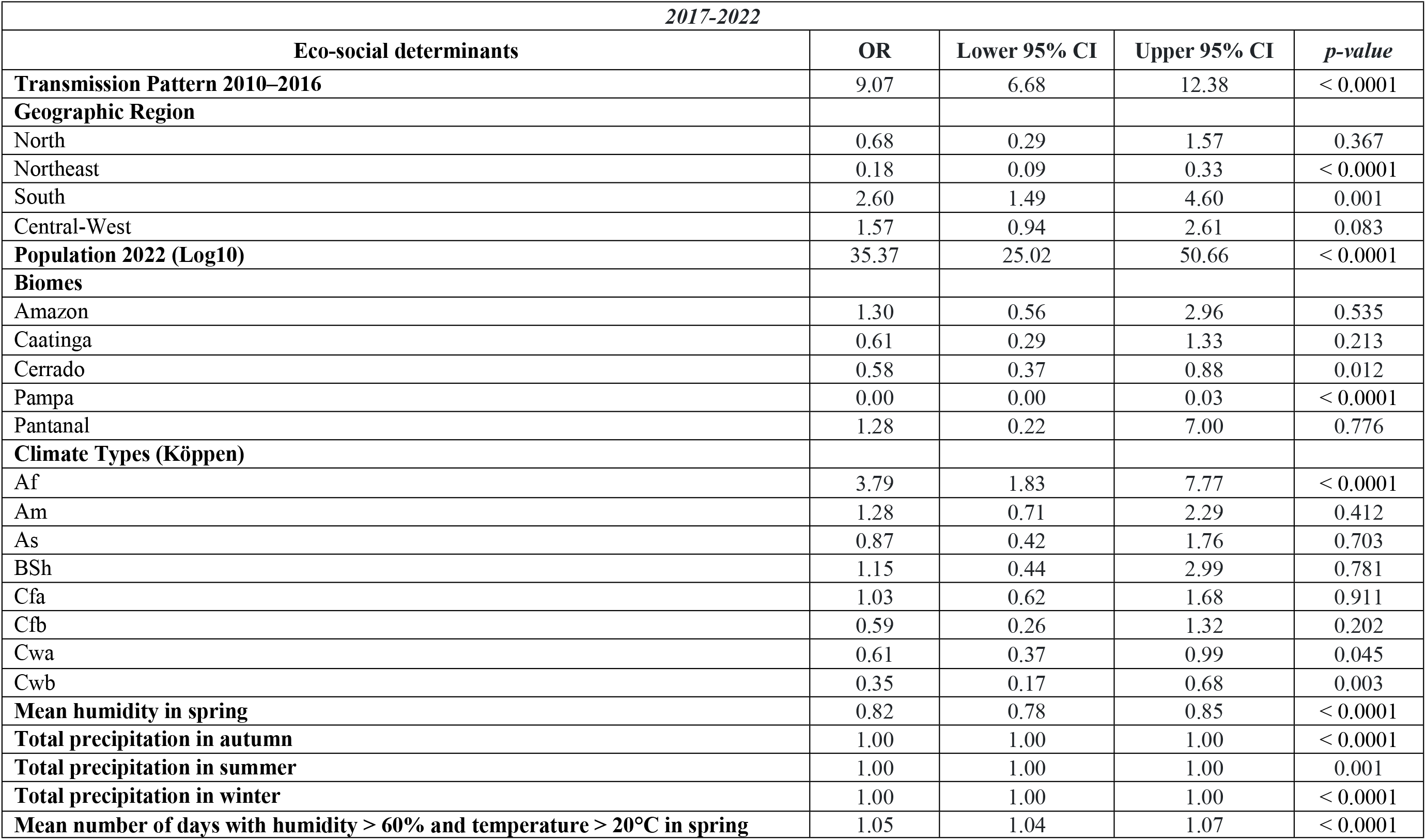
Ecological and social factors related to the odds of continuous dengue transmission in Brazilian municipalities, 2017–2022.

Previous transmission type was a strong predictor of the current type, since municipalities with continuous transmission in 2010–2016 had 9.07 times the adjusted odds of being classified as having continuous transmission in 2017–2022 (95% CI = 6.68–12.38). After controlling for this effect, population size remained a significant predictor but with a reduced effect (OR = 35.37, 95% CI = 25.02–50.66) compared with the 2010–2016 model, which did not contain the previous status as a covariate. The South region remained a predictor of continuous transmission (OR = 2.60, 95% CI = 1.49–4.60), whereas municipalities in the Northeast kept the lowest odds (OR = 0.18, 95% CI = 0.09–0.33) compared with the Southeast (reference). Among biome types, only the Cerrado had lower odds of continuous transmission (OR = 0.58, 95% CI = 0.37–0.88), as in the previous period, while Pantanal and Amazon were no longer retained as predictors in the final model. Among Köppen climate types, Cfa no longer showed higher odds as observed in the previous period, whereas Af showed higher odds of continuous transmission (OR = 3.79, 95% CI = 1.83–7.77), and Cwa and Cwb showed lower odds.

In contrast to the 2010–2016 model, mean temperature did not remain a strong predictor. Among the seasonal climatic variables retained in the final model, total precipitation during autumn, summer, and winter had odds ratios close to 1.00 for each 1-mm increase, while mean spring relative humidity corresponded to lower odds (OR = 0.82, 95% CI = 0.78–0.85). The number of spring days simultaneously exceeding 20 °C and 60% relative humidity remained a predictor of continuous transmission, corresponding to higher odds (OR = 1.05, 95% CI = 1.04– 1.07).

Comparison of the two periods showed that some estimates remained relatively similar, whereas others moved closer to the null or changed direction. The regional estimate for the South was similar in both periods (OR = 2.40 in 2010–2016 and OR = 2.60 in 2017–2022). In contrast, the estimates for the Northeast and Cerrado were closer to 1 in the second period, changing from OR = 0.02 to OR = 0.18 for the Northeast and from OR = 0.25 to OR = 0.58 for the Cerrado. Population size continued to correspond to higher odds of continuous transmission, although the estimated OR was lower in 2017–2022 than in 2010–2016. Greater variation was observed among climatic variables. Cfa showed higher odds relative to Aw in 2010–2016, whereas its estimate was close to the null in 2017–2022. The most notable change was observed for the number of spring days simultaneously exceeding 20 °C and 60% relative humidity, which corresponded to lower odds of continuous transmission in 2010–2016 (OR = 0.53, 95% CI = 0.37–0.75) but higher odds in 2017–2022 (OR = 1.05, 95% CI = 1.04–1.07). However, direct comparisons of effect magnitudes between periods should be interpreted cautiously because the 2017–2022 model additionally included previous transmission classification.

Overall, population size and geographic region showed relatively consistent patterns in the odds of continuous transmission across the two periods, whereas biome, climate type, and seasonal climatic conditions showed greater temporal variation. Previous transmission classification also contributed substantially to the 2017–2022 model, indicating persistence in municipal dengue transmission patterns over time.

## Discussion

This study used a reproducible framework to identify five dengue transmission patterns across Brazilian municipalities and to assess transition between these patterns over time. Although most municipalities remained in the same pattern of transmission between 2010–2016 and 2017–2022, transitions toward higher-persistence patterns were more frequent than in the opposite direction. The increase in epidemic and persistent transmission, together with the marked reduction in municipalities with no-detected transmission, indicates that dengue expansion in Brazil involved both geographic spread and shifts toward more sustained transmission. However, this process was far from uniform, and followed distinct regional trajectories. The five transmission patterns reflect the interaction of demographic, climatic, epidemiological, and local environmental conditions^35,36^. Persistent transmission remained relatively uncommon and was concentrated mainly in larger and metropolitan municipalities, consistent with evidence that sustained dengue circulation is more likely in highly urbanized settings where large populations, suitable conditions for *Aedes aegypti*, connectivity, and repeated viral introductions can maintain transmission over time^37,38^. Epidemic transmission, in contrast, was characterized by large seasonal peaks, consistent with the importance of seasonal environmental conditions in shaping outbreak timing and magnitude^39^. Particularly relevant was the predominance of the episodic/epidemic pattern in both periods and the frequent transitions into and out of this category. Rather than representing fixed states, the patterns appear to describe different positions along a dynamic transmission spectrum. The episodic/epidemic category may therefore be particularly informative for surveillance because it identifies municipalities in which recurrent transmission is already established but may still shift toward either more or less persistent dynamics as epidemiological and environmental conditions change^40,41^.

Larger population size corresponded to substantially higher odds of continuous transmission in both study periods. Larger populations provide larger pools of susceptible individuals and may sustain more extensive human–vector contact networks, while larger urban centers are also generally more connected and therefore more frequently exposed to viral introductions from other transmission areas. Population size should therefore be interpreted as an indicator of multiple demographic and connectivity-related processes that favor sustained dengue circulation^12,18^.

The results also point to a stability of transmission patterns as previous transmission history was also an important predictor of transmission status in 2017–2022. Municipalities with continuous transmission during 2010–2016 were substantially more likely to remain with continuous transmission in the subsequent period. This temporal persistence suggests that current dengue risk is strongly conditioned by the municipality’s previous epidemiological trajectory and possibly by relatively stable underlying characteristics that are not fully captured by short-term fluctuations in incidence.

Regional differences further illustrate the changing geography of dengue in Brazil^42^. Municipalities in the South had higher adjusted odds of continuous transmission than those in the Southeast in both periods. This result does not imply a greater absolute dengue burden in the South, rather, it reflects differences in the probability of belonging to the continuous-transmission category after accounting for the other variables included in the models. The emergence of persistent transmission in southern municipalities is particularly important because it is consistent with the documented expansion of dengue into areas historically characterized by more limited transmission, potentially in association with climatic anomalies, urban connectivity, and increasingly suitable environmental conditions^43,44,45^. Conversely, municipalities in the Northeast had lower adjusted odds of continuous transmission in both periods,while municipalities in the Cerrado had lower adjusted odds of continuous transmission than those in the Atlantic Forest. The estimated effects of biome categories also varied between periods: municipalities in the Amazon, Cerrado, and Pantanal biomes had lower adjusted odds of continuous transmission than those in the Atlantic Forest in 2010–2016, whereas only the Cerrado remained negatively associated with continuous transmission in 2017–2022. These results should not be interpreted as indicating protection from dengue^4,46^. Both the Northeast and Cerrado contain municipalities with epidemic and persistent transmission, and the observed associations may reflect differences in population distribution, land use, seasonal water availability, connectivity, surveillance, and other territorial characteristics not fully represented in the models^47,48^. Together with the transition matrices, these findings reinforce that national dengue expansion results from heterogeneous regional processes rather than from a single uniform pathway of intensification^47,49,50^.

The effect of climatic variables also differed between study periods, reinforcing the complexity of the relationship between environmental conditions and sustained dengue transmission^51^. During 2010–2016, municipalities with Cfa climate, higher autumn temperatures, and higher summer humidity showed higher odds of continuous transmission, and several measures of the seasonal frequency of warm or humid conditions. During 2017– 2022, municipalities with Af climate and a greater number of spring days with suitable conditions for transmission ( temperature > 20 °C and relative humidity > 60%) showed higher odds of continuous transmission, whereas municipalities with Cwa or Cwb climate types and those with higher mean spring relative humidity showed lower odds. Particularly noteworthy was the contrasting pattern observed for the number of suitable spring days corresponding to lower odds of continuous transmission in 2010–2016 but higher odds in 2017–2022.

The presence of effects in different directions does not necessarily indicate contradictory results. Instead, it may reflect nonlinear responses, compound effects among seasonal variables, interactions between temperature, humidity, rainfall, and water availability^52,53^, as well as differences in the underlying epidemiological context between periods. Temperature and humidity influence mosquito development, survival, biting activity, and viral replication, but these effects depend on their magnitude, timing, duration, and interaction with other environmental conditions^42,54^. Large-scale climate variability, including *El Niño* and *La Niña*, can further modify regional temperature and precipitation regimes and influence dengue epidemic risk^55,56,57^. However, because these phenomena and long-term climate trends were not explicitly modeled in this study, the differences observed between periods should not be directly attributed to climate change.

This study has significant strengths. First, it included all 5,570 Brazilian municipalities over more than a decade, allowing dengue transmission dynamics to be examined across the country’s considerable geographic and socio-ecological diversity. Second, the use of epidemiological descriptors captured dimensions of transmission that are not only represented by incidence, but epidemic peak characteristics, transmission continuity, case-free periods, and seasonality. Applying the classification independently to the two periods resulted in comparable transmission structures, supporting the reproducibility of the framework and enabling municipal trajectories to be examined over time. Third, the integration of epidemiological, climatic, ecological, demographic, and infrastructure information provides a broad context for examining variation in the odds of continuous transmission across ecological, climatic, demographic, and infrastructure characteristics. Finally, incorporating previous transmission status into the second-period model allowed temporal persistence to be evaluated explicitly and linked the municipality-level transition analysis with the regression results.

These findings should be interpreted in light of some limitations. Dengue notification data are subject to underreporting, differences in healthcare access, variation in diagnostic and notification practices, and incomplete laboratory confirmation. The co-circulation of dengue, Zika, and chikungunya may also have affected clinical diagnosis and case classification, particularly during the years surrounding their introduction in Brazil. Because the analysis was conducted at the municipal level, aggregated indicators may conceal substantial within-municipality heterogeneity, and the ecological design does not support individual-level or causal interpretations. Important factors such as human mobility, vector abundance, circulating dengue serotypes, population immunity, and the intensity of local vector-control interventions were not available consistently for all municipalities and study years. The regression models also did not explicitly account for spatial dependence, interactions among predictors, or uncertainty in cluster classification. In addition, grouping the five transmission patterns into sporadic and continuous categories improved model stability and interpretability but necessarily reduced some of the epidemiological distinctions captured by the original five-pattern framework.

Overall, our findings show that dengue expansion in Brazil involves more than the appearance of cases in new locations. It also involves changes in the way transmission is sustained over time, with municipalities moving between episodic, epidemic, and persistent dynamics. Although comparable processes have been described in other tropical settings, including Thailand and Indonesia, Brazil’s geographic and socio-ecological diversity produces distinct combinations of demographic, climatic, and ecological conditions that shape local transmission trajectories^57,58^. Surveillance strategies should therefore consider both a municipality’s current transmission pattern and its previous trajectory. Municipalities moving from no-detected or episodic transmission toward epidemic patterns may represent important targets for early surveillance and intervention, whereas municipalities with persistent transmission may require sustained and integrated control rather than responses concentrated only around epidemic peaks. Incorporating transmission-pattern trajectories alongside climate information and municipal characteristics may help identify areas undergoing epidemiological transition and support surveillance and control strategies that are better adapted to local and regional dengue dynamics.

## Acknowledgments

We acknowledge the Infodengue team for insights and discussions throughout the study. This study was partially financed by the Coordenação de Aperfeiçoamento de Pessoal de Nível Superior, Brazil (CAPES), Finance Code 001. IFA received a Pós-Doutorado Nota 10 (PDR-10) fellowship from FAPERJ – Fundação Carlos Chagas Filho de Amparo à Pesquisa do Estado do Rio de Janeiro (Process E-26/202.811/2026). This work was also funded by the Mosqlimate project (Wellcome Trust grant agreement 226088/Z/22/Z). RML was funded by the European Union (Marie Sklodowska-Curie Actions, grant agreement 101109642). RML acknowledges support from Wellcome Trust (HARMONIZE 224694/Z/21/Z and IDExtremes 226069/Z/22/Z) and the European Union’s Horizon Europe research and innovation program (E4Warning, grant agreement 101086640, and IDAlert, grant agreement 101057554). CTC acknowledges the Conselho Nacional de Desenvolvimento Científico e Tecnológico (CNPq - Brazil) for financial support [301977/2025-9] and Wellcome Trust (IDExtremes 226069/Z/22/Z).

## Authors’ contributions

IFA and RML contributed to study conceptualization, data curation, methodological design, formal analysis, visualization, interpretation of results, and writing of the original draft.

CTC contributed to study conceptualization, methodological design, formal analysis, interpretation of results, supervision, and critical revision of all stages of the manuscript. ECA contributed to the statistical modeling, interpretation of modeling results, and manuscript revision. FCC and RL contributed the interpretation of results and critical revision of the manuscript. All authors reviewed and approved the final version of the manuscript.

## Supporting information

**Suplementary files. Supplementary file for “Why is dengue unevenly distributed across Brazil? Socio-ecological determinants of municipality-level transmission patterns”**

S1 Fig. **Map of Brazil showing the states and regions.** Distribution of Brazilian states by region: North (Acre, AC; Amapá, AP; Amazonas, AM; Pará, PA; Rondônia, RO; Roraima, RR; Tocantins, TO); Northeast (Alagoas, AL; Bahia, BA; Ceará, CE; Maranhão, MA; Paraíba, PB; Pernambuco, PE; Piauí, PI; Rio Grande do Norte, RN; Sergipe, SE); Central-West (Federal District, DF; Goiás, GO; Mato Grosso, MT; Mato Grosso do Sul, MS); Southeast (Espírito Santo, ES; Minas Gerais, MG; Rio de Janeiro, RJ; São Paulo, SP); and South (Paraná, PR; Rio Grande do Sul, RS; Santa Catarina, SC). Layer service credits: Sources:https://www.ibge.gov.br/geociencia

S2 Fig. **Map of Brazil showing municipal-level Köppen climate classification and predominant biomes. (A) Köppen climate type by municipality. (B) Predominant biome by municipality.** Brazilian state abbreviations are shown on both maps. Distribution of Brazilian states by region: North; Northeast; Central-West; Southeast ; and South. Layer service credits: Brazilian Institute of Geography and Statistics (IBGE), municipal territorial boundaries. Layer service credits: Sources:https://www.ibge.gov.br/geociencias/organizacao-do-territorio/malhas-territoriais/15774-malhas.html?=&t=downloads.

S3 Fig. **Pairwise correlations among the epidemiological descriptors used to characterize dengue transmission patterns.** Panel A shows the correlation matrix for the complete set of descriptors, whereas panel B shows the matrix after removing highly correlated descriptors using a correlation threshold greater than 0.80. Values within cells represent correlation coefficients. Orange indicates positive correlations, blue indicates negative correlations, and color intensity reflects the magnitude of the association.

S4 Fig. **Forest plot of odds ratios (OR) with 95% confidence intervals from the binomial logistic regression model for the determinants of dengue transmission in Brazil, 2010– 2016.** Odds ratio (OR) values were capped at a maximum value of 3.0 to improve graphical visualization, due to the presence of extreme values that hindered clear representation of the results.

S5 Fig. **Forest plot of odds ratios (OR) with 95% confidence intervals from the binomial logistic regression model for the determinants of dengue transmission in Brazil, 2017– 2022.** Odds ratio (OR) values were capped at a maximum value of 3.0 to improve graphical visualization, due to the presence of extreme values that hindered clear representation of the results.

**S1 Table. Changes in dengue transmission patterns between 2010–2016 and 2017–2022 by Brazilian geographic region.**

S2 Table. **Ecological and social determinants, their definitions, and units.** Autumn, March 21 to June 20. Winter, June 21 to September 20. Spring, September 21 to December 20. Summer, December 21 to March 20.

## Data Availability

The datasets generated and/or analysed during the current study are available in the Epidynamics GitHub repository (https://github.com/iasmimalmeida/Epidynamics).

## References

1. WHO - World Health Organization. Launches global strategic plan to fight rising dengue and other *Aedes*-borne arboviral diseases. [cited 24 Feb 2026]. Available: https://www.who.int/news/item/03-10-2024-who-launches-global-strategic-plan-to-fight-rising-dengue-and-other-Aedes-borne-arboviral-diseases

2. Codeco CT, Oliveira SS, Ferreira DAC, Riback TIS, Bastos LS, Lana RM, et al. Fast expansion of dengue in Brazil. The Lancet Regional Health – Americas. 2022;12.

3. Almeida IF de, Codeço CT, Lana RM, Bastos LS, Oliveira S de S, Ferreira DA da C, et al. The expansion of chikungunya in Brazil. The Lancet Regional Health – Americas. 2023;25.

4. Gouveia AS, Gomes MF da C, Almeida IF de, Lana RM, Bastos LS, Bianchi LM, et al. Unraveling regional variability in Dengue outbreaks in Brazil: leveraging the Moving Epidemics Method (MEM) and climate data to optimize vector control strategies. PLOS Neglected Tropical Diseases. 2025;19: e0013175.

5. Sansone NMS, Boschiero MN, Marson FAL. Dengue outbreaks in Brazil and Latin America: the new and continuing challenges. International Journal of Infectious Diseases. 2024;147: 107192.

6. Romano CM, de Matos AM, Araújo ESA, Villas-Boas LS, da Silva WC, Oliveira OMNPF, et al. Characterization of Dengue virus type 2: new insights on the 2010 Brazilian epidemic. PLoS One. 2010;5: e11811.

7. Temporão JG, Penna GO, Carmo EH, Coelho GE, Azevedo R do SS, Nunes MRT, et al. Dengue Virus Serotype 4, Roraima State, Brazil. Emerg Infect Dis. 2011;17: 938– 940.

8. Mascarenhas MDM, Batista FM de A, Rodrigues MTP, Barbosa O de AA, Barros VC. Ocorrência simultânea de COVID-19 e dengue: o que os dados revelam? Cad Saúde Pública. 2020;36: e00126520.

9. Alvarado-Velez AK, Ibarra-Guevara JZ, Mosquera-Freire EG, Valverde-González CA. Factores epidemiológicos, sociales y ecológicos del dengue en Ecuador [Epidemiological, social and ecological factors of dengue in Ecuador]. Sanitas Revista arbitrada de ciencias de la salud. 2024;3: 46–53. doi:10.62574/trrfd156

10. Launé, Cunha de Sá L, Batista Moutinho FF. Persistência da dengue no Brasil: a culpa é só do mosquito? | EBSCOhost. 1 jul. 2024. p. 1.

11. Dias RIR, Oliveira T de S, Farias BRD, Diniz M de LP, Oliveira ÁG de SC, Carvalho Keilla A de O, et al. Impacto das medidas de prevenção e promoção da saúde na epidemiologia da dengue no Brasil: uma revisão sistemática. Brazilian Journal of Implantology and Health Sciences. 2024;6: 1069–1078.

12. Almeida IF de, Lana RM, Codeço CT. How heterogeneous is the dengue transmission profile in Brazil? A study in six Brazilian states. PLOS Neglected Tropical Diseases. 2022;16: e0010746.

13. IBGE - Instituto Brasileiro de Geografia e Estatística. [cited 1 Jul 2024]. Available: https://www.ibge.gov.br/pt/inicio.html.

14. SINANWEB - Sistema de Informação de Agravos de Notificação online. Sinan Dengue/Chikungunya. [cited 18 Mar 2025]. Available: https://portalsinan.saude.gov.br/sinan-dengue-chikungunya

15. InfoDengue. InfoDengue: Real-time dengue monitoring in Brazil. Available from: https://info.dengue.mat.br/ [cited 18 Mar 2025].

16. IBGE - Instituto Brasileiro de Geografia e Estatística. Biomas. [cited 24 Feb 2025]. Available https://www.ibge.gov.br/geociencias/informacoes-ambientais/vegetacao/15842-biomas.html?=&t=downloads

17. IBGE - Instituto Brasileiro de Geografia e Estatística. Climas. [cited 18 Mar 2025]. Available: https://www.ibge.gov.br/geociencias/informacoes-ambientais/climatologia/15817-clima.html

18. Almeida IF de, Codeço CT, Lana RM. Beyond the metropolises: the decentralization of chikungunya to non-metropolitan areas across Brazil. Cadernos de Saúde Pública. 2026;42.

19. IBGE REGIC - Instituto Brasileiro de Geografia e Estatística. Regiões de influência das cidades. 2024 [cited 18 Mar 2025]. Available from: https://www.ibge.gov.br/geociencias/organizacao-do-territorio/redes-e-fluxos-geograficos/15798-regioes-de-influencia-das-cidades.html

20. Copernicus. (2025) Copernicus: Europe’s eyes on Earth. Available from: https://www.copernicus.eu [cited 18 Mar 2025].

21. Mosqlimate. (2025) Mosqlimate: Mosquito and Climate Monitoring Platform. Available from: https://mosqlimate.org [cited 18 Mar 2025].

22. Gomes JPM, Ribas IM, Valadares PAR, Jardim LS, Nogueira MC, Ferreira C de CM, et al. Relação entre temperatura do ar e incidência de dengue: estudo de series temporais em Minas Gerais, Brasil (2010-2019). Cad Saúde Pública. 2024;40: e00076723.

23. Liu X, Wang Y, Zhao X-Q. Dynamics of a periodic Chikungunya model with temperature and rainfall effects. Communications in Nonlinear Science and Numerical Simulation. 2020;90: 105409.

24. Araújo RAF, Uchôa NM, Alves JMB. Influência de Variáveis Meteorológicas na Prevalência das Doenças Transmitidas pelo Mosquito *Aedes aegypti*. Rev bras meteorol. 2019;34: 439–447.

25. Breda R, Motta A de S da. Análise da influência de determinantes meteorológicos na periodicidade de epidemias de dengue em Porto Alegre. Analysis of the influence of meteorological determinants on the periodicity of dengue epidemics in Porto Alegre. 2024 [cited 18 Mar 2025].

26. R Core Team. R: A language and environment for statistical computing. Vienna, Austria: R Foundation for Statistical Computing; 2024. Available from: https://www.R-project.org/

27. Kassambara A. (2017) Determining The Optimal Number Of *Cluster*s: 3 Must-Know Method. Datanovia.

28. Lenssen L, Schubert E. (2024) Medoid Silhouette *cluster*ing with automatic *cluster* number selection. Information Systems. 120: 102290.

29. Fakhruddin M, Putra PS, Wijaya KP, Sopaheluwakan A, Satyaningsih R, Komalasari KE, et al. Assessing the interplay between dengue incidence and weather in Jakarta via a clustering integrated multiple regression model. Ecological Complexity. 2019;39: 100768.

30. Akaike H. A new look at the statistical model identification. IEEE Transactions on Automatic Control. 1974;19: 716–723.

31. Finch E, Chang C, Kucharski A, Sim S, Ng L-C, Lowe R. Climate variation and serotype competition drive dengue outbreak dynamics in Singapore. Nat Commun. 2025;16: 11364. doi:10.1038/s41467-025-66411-6

32. Nagelkerke, NJD. A note on a general definition of the coefficient of determination. Biometrika. 1991;78: 691–692. doi:10.1093/biomet/78.3.691

33. McFadden D. Conditional logit analysis of qualitative choice behavior. In: Zarembka P, editor. Frontiers in Econometrics. New York: Academic Press; 1974. p. 105–142.

34. Robin X, Turck N, Hainard A, Tiberti N, Lisacek F, Sanchez J-C, Müller M. pROC: an open-source package for R and S+ to analyze and compare ROC curves. BMC Bioinformatics. 2011;12:77. doi:10.1186/1471-2105-12-77

35. Lowe R, Lee SA, O’Reilly KM, Brady OJ, Bastos L, Carrasco-Escobar G, et al. Combined effects of hydrometeorological hazards and urbanisation on dengue risk in Brazil: a spatiotemporal modelling study. The Lancet Planetary Health. 2021;5: e209– e219.

36. de Sousa SC, Carneiro M, Eiras ÁE, Bezerra JMT, Barbosa DS. Factors associated with the occurrence of dengue epidemics in Brazil: a systematic review. Rev Panam Salud Publica. 2021;45: e84.

37. Olson MF, Juarez JG, Kraemer MUG, Messina JP, Hamer GL. Global patterns of aegyptism without arbovirus. PLOS Neglected Tropical Diseases. 2021;15: e0009397.

38. Lima AM de, Corrêa AP de V, Uehara SC da SA. Influência dos indicadores socioeconômicos na distribuição dos casos suspeitos de dengue no município de São Carlos-SP. Physis. 2024;34: e34009.

39. Barrera R, Amador M, MacKay AJ. Population Dynamics of *Aedes aegypti* and Dengue as Influenced by Weather and Human Behavior in San Juan, Puerto Rico. PLOS Neglected Tropical Diseases. 2011;5: e1378.

40. Cao Z, Liu T, Li X, Wang J, Lin H, Chen L, et al. Individual and Interactive Effects of Socio-Ecological Factors on Dengue Fever at Fine Spatial Scale: A Geographical Detector-Based Analysis. International Journal of Environmental Research and Public Health. 2017;14: 795.

41. de Jesus ACP, Fonseca PLC, Alves HJ, Bonfim DM, Dutra JVR, Moreira FRR, et al. Retrospective epidemiologic and genomic surveillance of arboviruses in 2023 in Brazil reveals high co-circulation of chikungunya and dengue viruses. BMC Med. 2024;22: 546.

42. Lima-Camara TN. A dengue é produto do meio: uma abordagem sobre os impactos do ambiente no mosquito *Aedes aegypti* e nos casos da doença. Rev bras epidemiol. 2024;27: e240048.

43. Codeço CT, Villela DAM, Coelho FC. Estimating the effective reproduction number of dengue considering temperature-dependent generation intervals. Epidemics. 2018;25: 101–111.

44. Barcellos C, Matos V, Lana RM, Lowe R. Climate change, thermal anomalies, and the recent progression of dengue in Brazil. Sci Rep. 2024;14: 5948.

45. Schreiber E, Hentges AP, Berlezi EM, Winkelmann ER. Epidemiology of dengue in Rio Grande do Sul, Brazil, in 2023: regional analysis and clinical outcomes. Revista Prevenção de Infecção e Saúde. 2024;10.

46. Sanabani SS. Epidemiology of dengue in Brazil: recent trends and public health response. Discov Public Health. 2025;22: 518. doi:10.1186/s12982-025-00937-4

47. Silva NS, Santos BM, Portella ALM, Souza IF de, Souza PJA de, Morais SKM, et al. O estado da arte da dengue no nordeste do Brasil. Research, Society and Development. 2023;12: e41121143695–e41121143695.

48. Andrade AC, Falcão LAD, Borges MAZ, Leite ME, Espírito Santo MM do. Are Land Use and Cover Changes and Socioeconomic Factors Associated with the Occurrence of Dengue Fever? A Case Study in Minas Gerais State, Brazil. Resources. 2024;13: 38.

49. Silva AAP da, Franquelino AR, Teodoro PE, Montanari R, Faria GA, Silva CHR da, et al. The fewer, the better fare: Can the loss of vegetation in the Cerrado drive the increase in dengue fever cases infection? PLOS ONE. 2022;17: e0262473.

50. Silva LT de M, Ferreira MCGD, Meneli MEC, Farias IML, Almeida GM de, Rocha SCP, et al. Análise do perfil epidemiológico de internações por dengue no Brasil entre 2019 a 2023. Brazilian Journal of Implantology and Health Sciences. 2024;6:2808– 2817.

51. Liu-Helmersson J, Stenlund H, Wilder-Smith A, Rocklöv J. Vectorial Capacity of Aedes aegypti: Effects of Temperature and Implications for Global Dengue Epidemic Potential. PloS one. 2014;9: e89783.

52. Descloux E, Mangeas M, Menkes CE, Lengaigne M, Leroy A, Tehei T, et al. Climate-Based Models for Understanding and Forecasting Dengue Epidemics. PLoS Negl Trop Dis. 2012;6: e1470.

53. Cuong HQ, Hien NT, Duong TN, Phong TV, Cam NN, Farrar J, et al. Quantifying the Emergence of Dengue in Hanoi, Vietnam: 1998–2009. PLOS Neglected Tropical Diseases. 2011;5: e1322.

54. Bezerra T de M, Matos CC. Dengue no Brasil: fatores socioambientais associados à prevalência de casos. Arquivos de Ciências da Saúde da UNIPAR. 2023;27:2685– 2698.

55. Petrova D, Lowe R, Stewart-Ibarra A, Ballester J, Koopman SJ, Rodó X. (2019) Sensitivity of large dengue epidemics in Ecuador to long-lead predictions of El Niño. Climate Services. 15: 100096.

56. Mokhtar S, Pittman Ratterree DC, Britt AF, Fisher R, Ndeffo-Mbah ML. Global risk of dengue outbreaks and the impact of El Niño events. Environmental Research. 2024;262: 119830.

57. Araújo EC, Oliveira SS, Codeço CT, Bastos LS, Ferreira DAC, Godinho V, et al. Relatório 03/26 do Grupo InfoDengue. Rio de Janeiro: PROCC/Fiocruz and EMAp/FGV; 2026 Aug 25.

58. Wilder-Smith A, Tissera H, Ooi EE, Coloma J, Scott TW, Gubler DJ. Preventing Dengue Epidemics during the COVID-19 Pandemic. Am J Trop Med Hyg. 2020;103: 570–571.

